# Prevalence and determinants of hypovitaminosis D among adults aged ≥50 in Iran based on the Bushehr Elderly Health (BEH) program

**DOI:** 10.64898/2026.12.01.26368842

**Authors:** Elahe Hesari, Tahsin Khaled Bashar, Mahnaz Sanjari, Kazem Khalagi, Khadije Maajani, Akram Farhadi, Iraj Nabipour, Zeinab Almasi, Mohammad Javad Mansourzadeh, Ramin Heshmat, Bagher Larijani, Farideh Razi, Noushin Fahimfar, Afshin Ostovar

## Abstract

**Objectives:** To estimate the prevalence of hypovitaminosis D (<20 and <30 ng/mL) and identify its associated factors among adults aged ≥50 years.

**Design:** Cross-sectional analysis of baseline data from the second recruitment of the Bushehr Elderly Health (BEH) program, collected between September 2015 and December 2016.

**Setting:** Bushehr, a coastal city in southern Iran with high year-round sun exposure.

**Participants:** Our study involved 1963 participants, out of which 841 (42.8%) were men and 1122 (57.2%) were women.

**Primary and secondary outcome measures:** Serum vitamin D [25(OH)D] levels were measured from blood samples. The primary outcome was the sex-stratified prevalence of hypovitaminosis D calculated using two cutoffs (<20 and <30 ng/mL). The secondary outcomes were the socio-demographic, dietary, lifestyle and clinical factors that were associated with hypovitaminosis D.

**Results:** Mean ages (standard deviation) of men and women at the beginning of the study were 62.9 (8.5) years and 61.6 (7.7) years, respectively. Crude prevalence of vitamin D deficiency was found to be 38.6% (95% CI: 36.2-41.1) based on the <20 ng/mL cutoff and 65.4% (95% CI: 63.3-67.5) based on the <30 ng/mL cutoff for plasma 25(OH)D levels. After adjusting for other variables, vitamin D supplement intake had the strongest negative association with hypovitaminosis D in both men (AOR: 0.26, 95% CI: 0.18–0.36) and women (AOR: 0.29, 95% CI: 0.22–0.38) based on the <30 ng/mL cutoff. On the other hand, hypercholesterolemia had the strongest positive association with increased hypovitaminosis D in men (AOR: 1.75, 95% CI: 1.18–2.60) and women (AOR: 1.63, 95% CI: 1.25–2.12).

**Conclusion:** A high prevalence of hypovitaminosis D was observed among middle-aged and older adults in Bushehr, Iran (2015–2016 data). These findings highlight a local public health challenge and support further assessment of context-appropriate interventions, given the potential sequelae of this deficiency, including musculoskeletal weakening and fractures.

**STRENGTHS AND LIMITATIONS OF THIS STUDY:**

- Strengths include a large sample size, standardized laboratory procedures for measuring 25(OH)D, and simultaneous adjustment for multiple variables in the logistic regression model.
- Accurately measuring sunlight exposure and comprehensive dietary data may require specific questionnaires that were not used in our study.
- Our study failed to incorporate physical activity levels despite previous studies showing strong associations with hypovitaminosis D.
- Geographically restricted population and the 2015–2016 data-collection period may limit national policy recommendations

## INTRODUCTION

Optimal vitamin D levels are necessary for having healthy bones, teeth, and strong muscles (1). In addition, vitamin D is involved in a range of other body processes such as neurocognitive function, metabolism, and immunity (2, 3). Increased mortality secondary to complicated pregnancy and preterm labor have been seen in infants born to mothers who had hypovitaminosis D during their pregnancies (4). In the middle-aged and older adult populations, hypovitaminosis D is associated with fractures, poor metabolism, and higher mortality (5, 6). Although not quantified as an independent cause in Global Burden of Disease estimates, low vitamin D levels are shown to pose a major threat to health and well-being on a global scale (7, 8).

Since vitamin D deficiency is of considerable clinical importance, the definition of hypovitaminosis D has evolved over the years. Until the late 1990s, hypovitaminosis D was defined as a serum level of 25-hydroxyvitamin D [25(OH)D] of less than 10 ng/mL (9). Recent evidence shows that levels above 30 ng/mL are associated with optimal musculoskeletal health; however, 20 ng/mL is also routinely used as the cutoff for normal serum levels of vitamin D (9). Alternative cutoffs are also used based on other factors such as age, medical context, and other specific requirements.

On a global scale, around 48% of the global population is estimated to have vitamin D deficiency [25(OH)D <20 ng/mL], while this figure is nearly three-fourths of the world’s population when the <30 ng/mL threshold is considered (7). Among the WHO regions, the Eastern Mediterranean (EMRO) region has the highest prevalence, and some meta-analyses have yielded deficiency pooled estimates as high as 71.8% and 85.1% (7, 10). According to a meta-analysis in 2016, the prevalence of hypovitaminosis D in Iran was around 61% in women and 46% in men based on the <20 ng/mL cutoff, highlighting a higher-than-global-average prevalence, particularly in women (11).

Darker skin color, high Body Mass Index (BMI), old age, seasonal variations, malnutrition, dietary habits, and the female sex are some of the factors that are known to be associated with low vitamin D levels (12–14). Additionally, concealing clothing and the tendency to stay indoors around the midday hours when the solar elevation angle is greater than 45 degrees (the ideal time for vitamin D synthesis) are some of the other contributing factors (15, 16). While baseline levels of vitamin D are necessary for the regular functioning of the body, sufficient levels are known to be a protective factor for various non-communicable diseases including cardiovascular disease, diabetes, and certain cancers, underscoring its public health significance (17). Owing to the necessity of vitamin D in calcium absorption and metabolism, low levels of this vitamin often exacerbate calcium deficiency, leading to more serious sequelae (18). Osteoporosis, a major consequence of poor vitamin D levels, is known to be associated with fractures, particularly in old age, leading to a reduced quality of life, disability, and increased mortality due to secondary causes (19, 20). Optimal vitamin D levels are also associated with a lower risk of Alzheimer’s disease, dementia, and cognitive impairment, especially in older adults (21). Moreover, immunity, musculoskeletal health, and normal gut function all hinge on sufficient vitamin D levels, and various diseases of these systems are strongly associated with vitamin D deficiency (22, 23).

Our study aims to estimate the prevalence of hypovitaminosis D (based on 2015-16 data) and the factors associated with hypovitaminosis D among the population aged ≥50 years in Bushehr city, a coastal city located in the southern part of Iran with low latitude and an abundance of sunlight exposure. The two separate deficiency cutoffs (20 ng/mL and 30 ng/mL) and sex-stratified analyses would provide a clearer picture about the status of vitamin D levels in this city. There is a considerable gap regarding our knowledge about the vitamin D status among the older population in this city and in Iran. Moreover, our study examines the associations of various factors with hypovitaminosis D in this understudied group.

## METHODS/DESIGN

### Study population

This cross-sectional analysis was conducted on the baseline data of the second recruitment of the Bushehr Elderly Health (BEH) program (24, 25). The BEH program is a prospective cohort study designed to estimate the prevalence (at baseline) and incidence (during follow-up) of non-communicable diseases and their determinants among the elderly population in Bushehr, Iran. A detailed description of the design, phases, and results of this cohort study has been published previously (24, 25). In the second recruitment phase, conducted from September 2015 to December 2016, a total of 2000 participants were selected through a multistage cluster random sampling method from the target population of adults aged ≥50 years residing in Bushehr city, southern Iran (24). Participants with severe cognitive impairment, terminal illness, or those who were institutionalized (e.g., residing in nursing homes) were excluded from the study.

### Variables measurement and definition

Blood tests were utilized to measure serum level of vitamin D of participants. Serum 25-hydroxyvitamin D [25(OH)D] concentrations were measured using a commercially available ELISA kit (Pishtaz Teb, Iran). The assay had a reported analytical sensitivity of 3.5 ng/mL. The intra-assay and inter-assay coefficients of variation (CVs) were less than 14% and 10%, respectively. According to the manufacturer, the kit standards were calibrated against NIST SRM 972 in accordance with the Vitamin D Standardization Program (VDSP).

A structured, study-specific questionnaire was developed for the BEH program. This questionnaire was used to collect demographic and socio-economic data and information about dietary habits, supplement intake, lifestyle, and health status. All the potential factors for hypovitaminosis D were considered in this study. Years of education was defined as the number of years the participant received education. Cigarette smoker status was determined as smokers and non-smokers if the participant was currently smoking or not. Abdominal obesity was defined as a waist circumference of above 102 cm and 88 cm for men and women, respectively. Direct exposure to sunlight, based on the surface area of the body exposed, was classified as either hands and face only or if the exposure was beyond hands and face. Participants were asked whether or not they had a minimum daily consumption of 60-75 grams of either red meat, chicken, fish, or prawn in at least one meal throughout the day. Dairy usage was determined if the participants consumed at least one standard serving of dairy per day. Usage of vitamin D supplements in the past 6 months was asked in the questionnaire.

Hypertension was defined as the presence of a systolic blood pressure ≥140 mm Hg or a diastolic blood pressure ≥90 mm Hg or current therapy with antihypertensive drugs. Hypertriglyceridemia was defined as fasting plasma triglyceride levels ≥150 mg/dL. Hypercholesterolemia was defined as cholesterol levels ≥200 mg/dL. Type 2 diabetes was defined as the presence of fasting plasma glucose (FPG) levels ≥126 mg/dL or HbA1C level ≥6.5% or current treatment with antidiabetic medications. Calcium supplement intake was considered as intake of any combination of calcium. We considered two cutoffs for defining hypovitaminosis D based on plasma 25(OH)D levels, 20 ng/mL and 30 ng/mL.

### Statistical analysis

Description of categorical data was via frequency (percentage), and for continuous data, mean (± standard deviation) was used. Comparison between the categorical variables was done through the Pearson’s chi-squared test, and continuous variables were compared using the independent samples t-test after data normality test. The crude and age-standardized prevalence of vitamin D deficiency was estimated separately in men and women. The age-standardized prevalence was calculated with the population distribution data obtained from the Iranian 2016 census.

Univariable and multivariable logistic regression analyses were used to examine factors associated with vitamin D deficiency. All potential factors were entered into univariable analysis and the variables that had p-values <0.20 were eligible for multivariable analysis. Eligible variables were then entered into a multivariable model using the backward elimination method with a removal criterion of p > 0.20 to select the final set of factors independently associated with vitamin D deficiency. Results were reported as adjusted odds ratios (AORs) with 95% CIs. All p-values <0.05 were considered to be statistically significant. Missing data were handled using a complete-case analysis, as the proportion of missing data was minimal (<2%). Stata 17 (Stata Statistical Software: Release 17. College Station, TX: StataCorp LLC, 2021. https://www.stata.com) was used for statistical analysis in this study.

### Reporting guideline

We used the Strengthening the Reporting of Observational Studies in Epidemiology (STROBE) reporting guideline (26) to draft this manuscript, and the STROBE reporting checklist (27) when editing, included as a supplement file.

### Ethics approval

This study was approved by the Research Ethics Committees of Bushehr University of Medical Sciences (BPUMS) and Tehran University of Medical Sciences (TUMS) (ethics code: IR.TUMS.EMRI.REC.1394.0036). A written informed consent was obtained from each participant prior to the study (24, 25). All research was performed following the relevant guidelines/regulations in accordance with the Declaration of Helsinki.

### Patient and public involvement

Patients and/or the public were not involved in the design, conduct, reporting, or dissemination plans of this study.

## RESULTS

Of the initial 2,000 participants, 37 were excluded due to missing data on hypovitaminosis D or other study variables. Missing values were minimal and scattered across variables, with no single variable having substantial missingness. The final analytical sample consisted of 1,963 participants, of which 841 (42.8%) were men and 1122 (57.2%) were women. The basic characteristics of the participants can be seen in Table 1. Mean ages (standard deviation) of men and women at the beginning of the study were 62.9 (8.5) years and 61.6 (7.7) years, respectively. Overall, 287 (34.1%) men and 978 (87.2%) women had abdominal obesity. Out of the total participants, 991 (88.3%) women and 764 (90.8%) men reported a minimum consumption of one serving of dairy product per day. A total of 1809 (92.2%) participants reportedly did not use sunscreen.

**Table 1.**
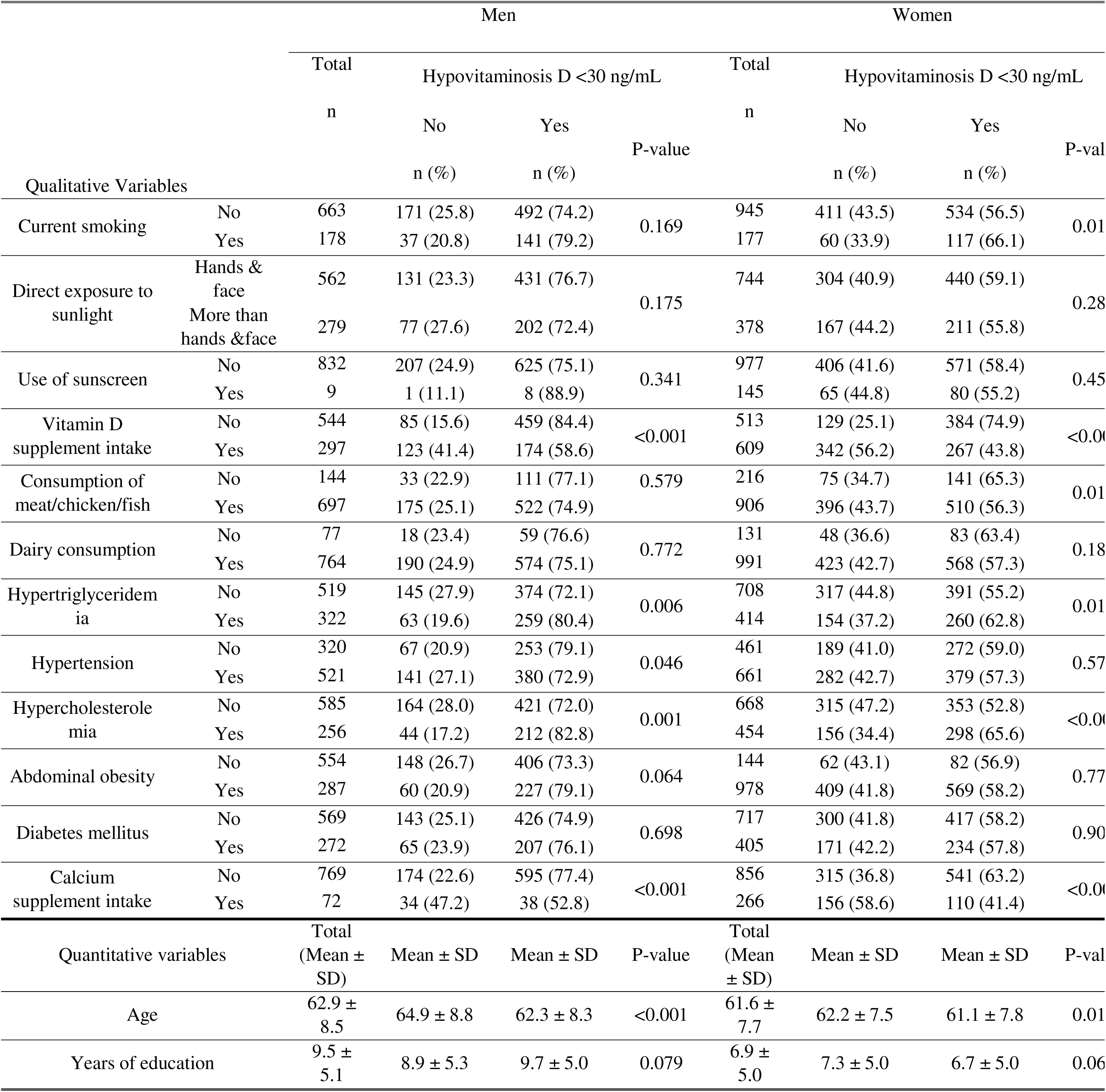
Characteristics of the study participants by sex [Values are presented as n (%). Percentages represent row percentages (distribution of hypovitaminosis D status within each category), stratified by sex.]

Table 2 shows the crude and age-standardized prevalences of hypovitaminosis D. Considering the cutoff value of <20 ng/mL, the crude prevalence was 38.6% (95% CI: 36.2–41.1%). After age standardization, the prevalence was estimated to be 42.4% (95% CI: 39.5–45.3%). The prevalence was higher in men (47.7%, 95% CI: 43.1–52.3%) compared to women (38.7%, 95% CI: 34.9–42.4%).

**Table 2.** Sex-stratified crude and age-standardized prevalence (percentage) of hypovitaminosis D based on two separate deficiency cutoffs (<20 ng/mL and <30 ng/mL).

|  | Hypovitaminosis D <20 ng/mL |  | Hypovitaminosis D <30 ng/mL |  |
|  | Prevalence (95% CI) | Age-standardized prevalence (95% CI) | Prevalence (95% CI) | Age-standardized prevalence (95% CI) |
|---|---|---|---|---|
| Women | 35.1 (32.0-38.1) | 38.7 (34.9-42.4) | 58.0 (55.1-60.9) | 61.3 (57.5-65.0) |
| Men | 43.4 (40.0-46.9) | 47.7 (43.1-52.3) | 75.3 (72.2-78.1) | 80.1 (76.5-83.7) |
| Total | 38.6 (36.2-41.1) | 42.4 (39.5-45.3) | 65.4 (63.3-67.5) | 69.0 (66.3-71.7) |

Using the cutoff value of <30 ng/mL, 65.4% (95% CI: 63.3–67.5%) of participants had hypovitaminosis D. This prevalence estimate increased after age standardization to 69.0% (95% CI: 66.3–71.7%) with the corresponding values of 80.1% (95% CI: 76.5–83.7%) in men and 61.3% (95% CI: 57.5–65.0%) in women. Figure 1 shows the crude prevalence values of hypovitaminosis D (<30 ng/mL) in men and women by age category. In women, the prevalence values in the ≥65 years and <65 years age categories were 53.7% (95% CI: 48.6–58.7%) and 60.2% (95% CI: 56.6–63.7%) respectively. In men, the respective prevalence values were 70.2% (95% CI: 64.9–74.9%) and 78.4% (95% CI: 74.7–81.8%). As shown in the figure, the prevalence of hypovitaminosis D in both sexes was lower in the ≥65 years age category.

**Figure 1.**
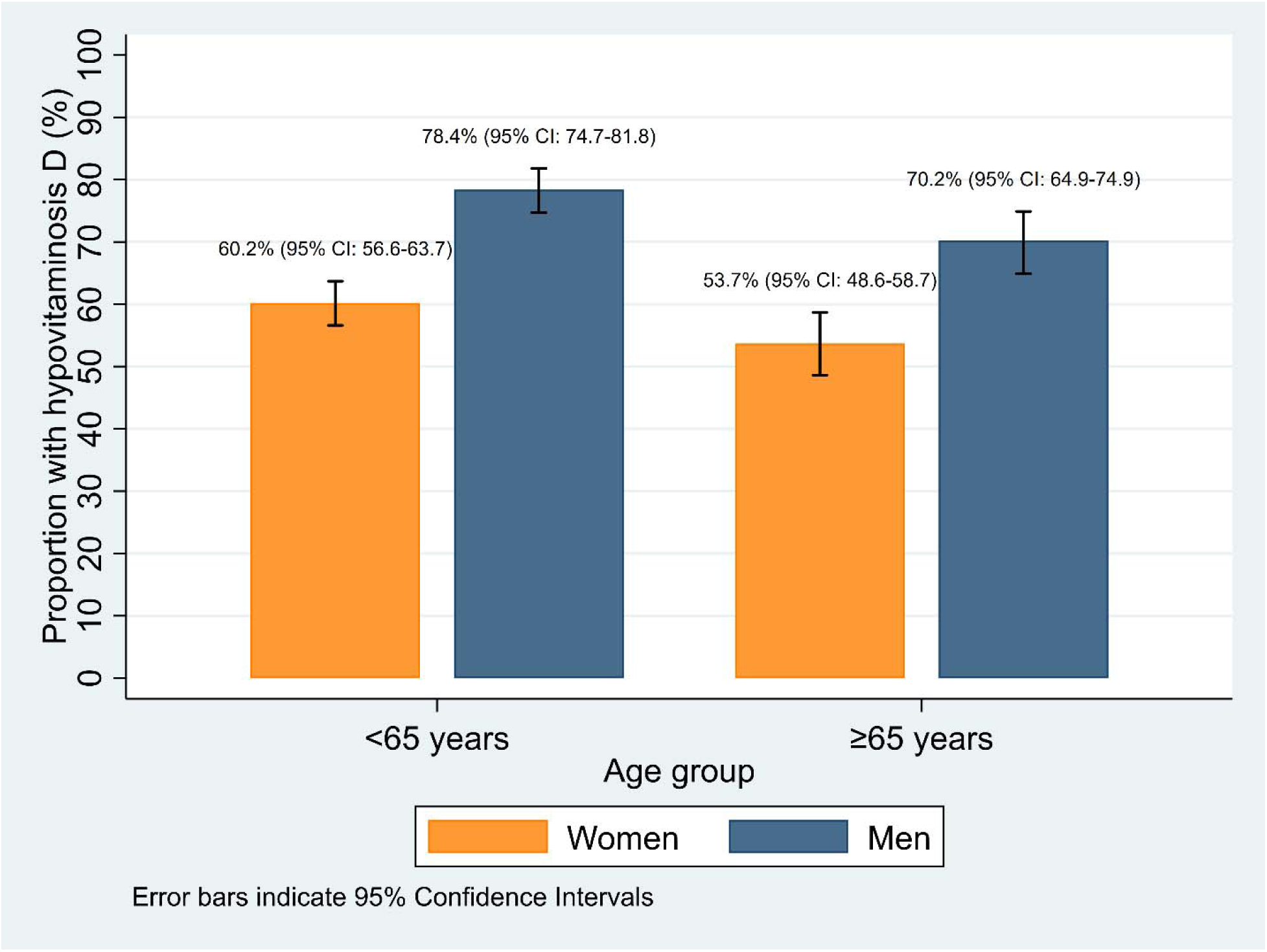
Crude prevalence of hypovitaminosis D (<30 ng/mL) in men and women by age category. Vertical lines are the 95% CIs around the mean prevalence values.

Table 3 shows the results of the univariable and multivariable analyses of factors associated with the prevalence of hypovitaminosis D (<30 ng/ml) in men and women. In univariable analysis, variables with univariable p-values <0.2 were eligible for multivariable analysis. In men, the variables that were ineligible for the multivariable analysis were use of sunscreen, consumption of meat/chicken/fish, dairy consumption, and diabetes mellitus. All these variables were not entered in the final multivariable analysis. In women, direct exposure to sunlight, use of sunscreen, hypertension, abdominal obesity, and diabetes mellitus were found to be ineligible.

**Table 3.**
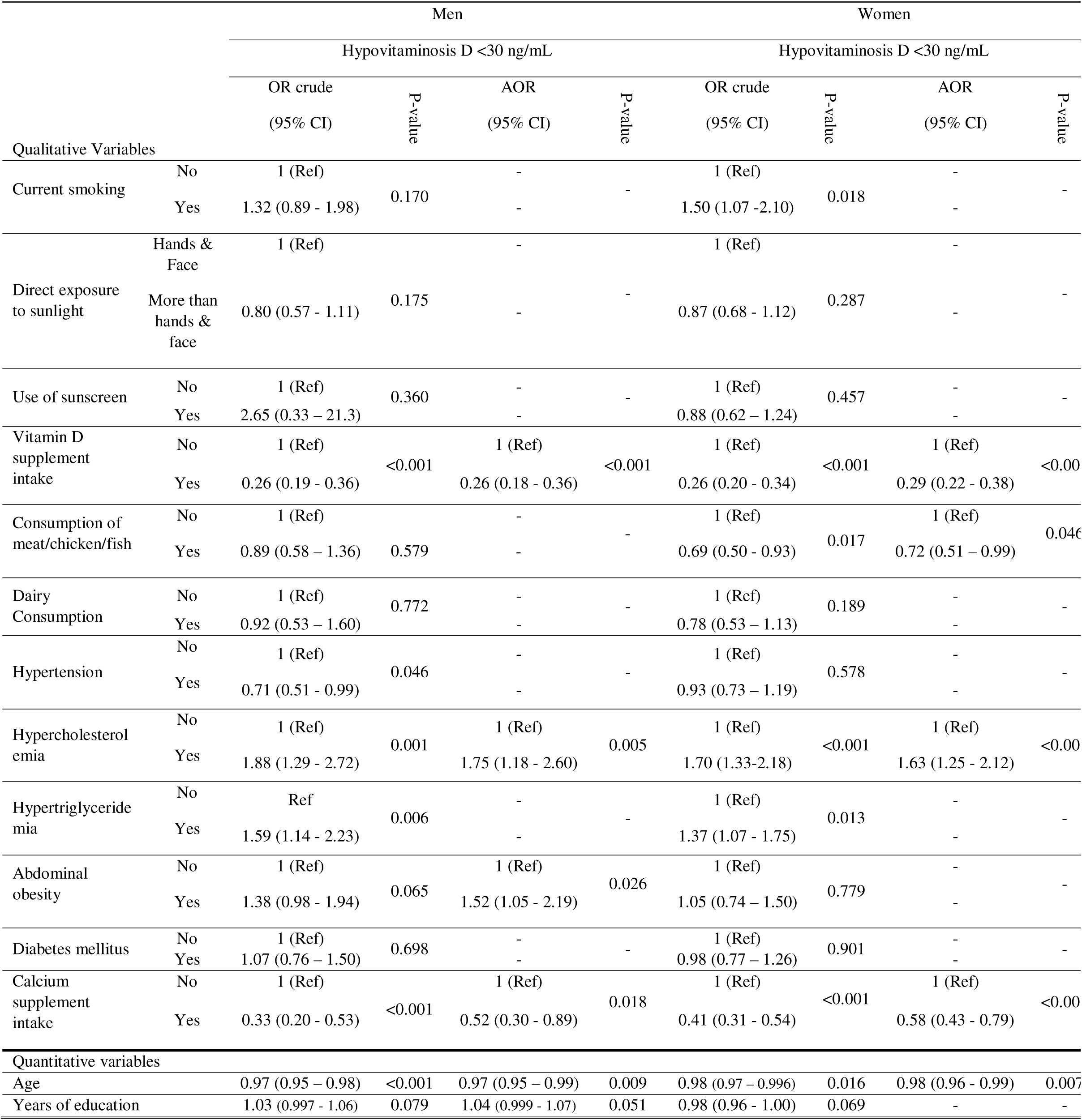
Univariable and multivariable logistic regression analyses of factors associated with hypovitaminosis D (25(OH)D <30 ng/mL) in men and women.

In men, following multivariable logistic regression, current smoking status, direct exposure to sunlight, hypertension, and hypertriglyceridemia were not retained in the model due to the predefined removal criterion of p > 0.20. Multivariable regression analysis showed that by adjusting with respect to the other variables, there was a significant inverse association between hypovitaminosis D and calcium supplement intake (AOR: 0.52, 95% CI: 0.30–0.89; P = 0.018), age (AOR: 0.97, 95% CI: 0.95–0.99; P = 0.009), and vitamin D supplement intake (AOR: 0.26, 95% CI: 0.18–0.36; P <0.001). Additionally, hypercholesterolemia (AOR: 1.75, 95% CI: 1.18–2.60; P = 0.005), and abdominal obesity (AOR: 1.52, 95% CI: 1.05–2.19; P = 0.026) were associated with an increased odds of hypovitaminosis D after adjusting for other variables. Finally, years of education (AOR: 1.04, 95% CI: 0.999–1.07; P = 0.051) had a non-significant positive association but it was retained in the model owing to its < 0.20 p-value.

In women, following multivariable logistic regression, current smoking status, dairy consumption, hypertriglyceridemia, and years of education were not retained in the multivariable model due to the predefined removal criterion of p > 0.20. The multivariable model in women showed that calcium supplement intake (AOR: 0.58, 95% CI: 0.43–0.79; P <0.001), consumption of meat/chicken/fish (AOR: 0.72, 95% CI: 0.51–0.99, P = 0.046), age (AOR: 0.98, 95% CI: 0.96–0.99; P = 0.007), and vitamin D supplement intake (AOR: 0.29, 95% CI: 0.22– 0.38; P <0.001) were negatively associated with hypovitaminosis D, while hypercholesterolemia increased the odds of hypovitaminosis D by 63% (AOR: 1.63, 95% CI: 1.25–2.12; P <0.001) after adjusting for other variables.

## DISCUSSION

This study measured the prevalence of hypovitaminosis D, using two separate cutoffs for deficiency and examined factors associated with this deficiency in 1963 adults aged ≥50 years in Bushehr, Iran (data collected 2015–2016). Crude prevalence was 65.4% (<30 ng/mL) and 38.6% (<20 ng/mL). Contrary to most global reports, men had a higher prevalence of hypovitaminosis D at both cutoffs. Following adjustment, hypercholesterolemia displayed the strongest positive association, and vitamin D supplementation showed the strongest negative association in both sexes. Age and calcium supplementation were associated with lower odds of hypovitaminosis D in both sexes. Abdominal obesity was associated with higher odds only in men, while consumption of meat/chicken/fish was significantly associated with lower odds in women after adjusting for other variables. The high prevalence observed in this geographically restricted sample highlights the local burden of hypovitaminosis D and supports further assessment of context-appropriate measures, while acknowledging the 2015–2016 data-collection period.

The age-standardized deficiency prevalence of 69.0% based on the <30 ng/mL cutoff is somewhat comparable to the nationwide multi-center estimate of 72-75% in 2008, although it is important to note the differences in deficiency definitions and that our estimate is age-standardized while the 2008 estimate was reported as a crude prevalence (28). According to a meta-analysis in Iran in 2018, heterogeneity was observed regarding the prevalence of hypovitaminosis D among the major cities of Iran, but the pooled prevalence for men was reported to be 45.64% (95% CI: 29.63%–61.65%) and 61.9% (95% CI: 48.85%–74.96%) for women based on the <20 ng/mL cutoff (11). This deficiency prevalence in men is very close to the value (47%) obtained from our study, but our study yielded a smaller prevalence for women (38%) based on the same cutoff. This could be attributed to the abundant sunlight due to Bushehr’s proximity to the Persian Gulf and the less urbanization leading to more outdoor time in a considerable percent of the population (29, 30). Similarly, global prevalence estimates (<30 ng/mL) of 77.4% and 81.5% in men and women respectively, could suggest a significantly lower deficiency level in women and comparable values for men when compared to our findings (7).

After adjustment, age displayed an inverse association with hypovitaminosis D in men (AOR: 0.97, 95% CI: 0.95–0.99) and in women (AOR: 0.98, 95% CI: 0.96–0.99). Various studies have revealed contradictory results with respect to age. In certain studies, it has been shown that deficiency increases with age due to the decreased synthesis of vitamin D in skin with age (5). On the other hand, some recent studies, like NHANES 2013-18, have found that the younger population has a higher prevalence of hypovitaminosis D, which could be attributed to obesity, urban lifestyle, low outdoor duration, and so forth (31). Also, older adults are more likely to be prescribed vitamin D and calcium supplements routinely, which could contribute to the lower prevalence of hypovitaminosis D in this age group. Furthermore, survivor bias may play a role where individuals with better health status and lower deficiency levels are more likely to live to older age compared to elderly participants with a potentially inferior diet, health status, and a higher chance of comorbidities. Years of education, as a proxy of socio-economic status, was not significantly associated with hypovitaminosis D in either sex after adjusting for other variables. In women, it was removed from the final model after multivariable analysis. In men, the positive association between years of education and hypovitaminosis D was marginally non-significant (AOR: 1.04, 95% CI: 0.999–1.07, P = 0.051) and retained in the final model due to its < 0.20 p-value. This direction is consistent with recent findings that have associated education inversely with vitamin D levels (32). A possible explanation for this could be the indoor employment of educated people, more formal clothing covering a larger proportion of the body, and an increased tendency to lead a sedentary and urban lifestyle.

While smoking has been known to be associated with hypovitaminosis D, it was removed from the final model in both sexes after adjustment. Many studies have established the potential role of smoking in lowering serum vitamin D levels (33). However, some findings align with our results, in which smoking was not found to be significantly associated with serum vitamin D levels (34). This could be due to various reasons including the definition of smoking, insufficient power to detect more delicate associations, or recent quitters identifying as non-smokers. A well-established source of vitamin D synthesis is sunbathing and exposure to sunlight (35). In women, sun exposure was ineligible for multivariable analysis. In men, it was entered in the final model but was not retained. No significant association could be established in either sex. Even when exposure beyond the hands and face was considered, the exposure area may not be sufficient, or the duration of exposure may not have been optimal, potentially diluting the association (36–38). Sunscreen use was not significantly associated in univariable analysis and was also ineligible for multivariable analysis in both sexes. Consistent with this, sunscreen use was not associated with hypovitaminosis D in some recent studies (39). However, studies reporting a significant association typically involved regular use among participants, application of a thick layer on the skin, and sunscreens with a high Sun Protection Factor (SPF) (40).

Vitamin D supplement intake had a strong inverse association with hypovitaminosis D in both men (AOR: 0.26, 95% CI: 0.18–0.36) and women (AOR: 0.29, 95% CI: 0.22–0.38), aligning with previous findings (41). This is because of the significantly high content of vitamin D in these supplements, which could potentially provide ≥ 800–2,000 IU/day, which is sufficient in many adults to raise 25(OH)D levels above 30 ng/mL and thus lower the odds of hypovitaminosis D (42). Also, calcium supplement intake displayed a strong inverse association with hypovitaminosis D in men (AOR: 0.52, 95% CI: 0.30–0.89) and in women (AOR: 0.58, 95% CI: 0.43–0.79). Calcium supplementation has generally displayed little to no association with serum 25(OH)D levels in prior similar studies (43). The strong association seen in our study could be due to the usage of supplements that are a combination of calcium and vitamin D, rather than calcium alone (44). Also, the participants using calcium might be more health literate, and calcium usage could be a proxy of a better lifestyle, a healthier diet, and a better socioeconomic status, translating into lower odds of vitamin D deficiency.

Dairy consumption showed no significant association with hypovitaminosis D in either sex in univariable analysis. It was eligible for adjusted analysis in women but it was not retained due to the previously mentioned criterion (p > 0.20). Consumption of meat/chicken/fish was ineligible for multivariable regression in men. However, in women, it was shown to have a significant negative association with vitamin D deficiency after adjusting for other variables (AOR: 0.72, 95% CI: 0.51–0.99, P = 0.046). Although these food items are a proven source of vitamin D, their consumption has not been consistently shown to raise 25(OH)D levels in some prior studies (45, 46). This could be attributed to the relatively low levels of vitamin D (100-200 IU or even lower) in the portions consumed daily in comparison to the daily requirement of vitamin D (600-800 IU/day) (42, 45, 47). In addition, the cuisine in southern Iran may involve overcooking and frying, which might result in lower bioavailability of vitamin D (48, 49). Alternatively, the lower odds of hypovitaminosis D with meat/chicken/fish consumption in women could be attributed to estrogen’s regulatory effects on vitamin D metabolism, potentially including increased vitamin D receptor expression and reduced catabolism (50). Hypertension was not retained in the adjusted model in men, while in women, it was not eligible for multivariable regression. Lack of a significant association between hypertension and hypovitaminosis D has been noted in other similar studies (51, 52). Although certain studies have shown minor associations, causality has not been established, and the weak association could be due to confounders like obesity and lifestyle (53).

Hypercholesterolemia displayed the strongest direct association with hypovitaminosis D in both men (AOR: 1.75, 95% CI: 1.18–2.60) and women (AOR: 1.63, 95% CI: 1.25–2.12). This strong association aligns with the findings of earlier studies (54). Lower levels of vitamin D are known to alter the lipid profile and cholesterol levels, which could be linked to hypercholesterolemia (55, 56). Although causality has not been firmly established, improvement in either could substantially impact the other (55). The relationship between hypertriglyceridemia and hypovitaminosis D has been found to be complex in previous findings. Some recent studies have found relatively modest associations between the two conditions (56, 57). However, the findings have been contradictory in this regard, and a study of Iranian subjects in 2018 found no significant association between hypertriglyceridemia and hypovitaminosis D (58). The association, if causal, could be a subtle one. This may explain why hypertriglyceridemia was not retained in the adjusted model but had a significant positive association in univariable analysis in both men and women.

In our study, abdominal obesity showed a significant association with vitamin D deficiency only in men (AOR: 1.52, 95% CI: 1.05–2.19), while in women it wasn’t even eligible for multivariable regression. A number of studies have yielded similar sex-specific associations (59, 60). This could partly be explained by the fact that men usually tend to accumulate more abdominal fat, which stores vitamin D, potentially leading to lower serum levels of 25(OH)D (61). Another explanation could be a phenomenon called volumetric dilution, whereby increased body volume due to obesity results in a greater distribution volume for vitamin D, leading to lowered serum 25(OH)D concentrations without precisely meaning decreased total body stores (62). Diabetes mellitus was ineligible for adjusted analysis and had no significant association in either sex in univariable analysis. Lack of a significant association has been noticed in a number of other studies as well (63). However, some recent evidence has suggested a potential inverse association between vitamin D levels and diabetes, although causality has not been firmly established (64).

Our study had several strengths, including the large sample size, use of standardized laboratory procedures for measurement, and simultaneous adjustment for multiple variables in the logistic regression model. One limitation of our study could be the relatively inadequate information on nutrition habits; for instance, Food Frequency Questionnaires (FFQs) might be required to gather comprehensive dietary data but were not used in our study (65). In addition, as previously mentioned, most food items may not be a very good source of vitamin D, and this could be aggravated by factors like cooking practices and prolonged storage (49, 66). Another limitation could be the difficulty in accurately measuring sunlight exposure, and specific questionnaires are often recommended to measure the association better (67). Reliance on self-reported data for variables like sunlight exposure and vitamin D supplementation could be prone to recall bias, leading to underestimation or overestimation. This could potentially distort the association between these variables and the outcome. Also, as our study was cross-sectional, it wasn’t possible to establish causality between the factors considered and hypovitaminosis D. Our study did not adjust for multiple comparisons; the borderline associations should be interpreted cautiously and require future confirmation. Finally, our study failed to incorporate physical activity levels despite previous studies showing strong associations with hypovitaminosis D, but previous findings have highlighted a lower-than-average energy expenditure in various age groups of Bushehr residents (68–70). It is recommended to incorporate physical activity status in future studies due to its proven association with vitamin D status.

## Conclusion

This study showed a high prevalence of hypovitaminosis D in the middle-aged and older adult population in the city of Bushehr, Iran, despite the geographical location and the abundance of sunlight. A higher prevalence of hypovitaminosis D was observed in men compared to women, unlike most previous findings. Following adjustment in both men and women, vitamin D supplement intake was the factor that had the strongest negative association with hypovitaminosis D, while hypercholesterolemia displayed the strongest positive association. The geographically restricted population and the 2015–2016 data-collection period should be noted when interpreting the results of this study. As vitamin D deficiency has been known to be linked with potential sequelae like fractures and musculoskeletal weakening, future research, including longitudinal studies, is recommended to establish temporality and to evaluate whether interventions such as supplementation programs would reduce the burden in this population.

## Data Availability

The data that support the findings of this study were obtained from the Bushehr Elderly Health (BEH) program. Restrictions apply to the availability of these data, as they were used under a data-sharing agreement for the current study. Data are, however, available from the BEH program upon reasonable request and with permission from Tehran University of Medical Sciences & Bushehr University of Medical Sciences.

## DECLARATIONS

### Ethics approval and consent to participate

This study was approved by the Research Ethics Committees of Bushehr University of Medical Sciences (BPUMS) and Tehran University of Medical Sciences (TUMS) (ethics code: IR.TUMS.EMRI.REC.1394.0036). A written informed consent was obtained from each participant prior to the study. All research was performed in accordance with relevant guidelines/regulations in accordance with the Declaration of Helsinki.

### Consent for publication

Not applicable

### Author contributions

Study design: NF, KK, RH, AO, BL. Data acquisition: MJM, MS, BL, AF, ZA, IN, RH, FR. Data analysis: KK, EH, KM, TKB, ZA. Data management: MS, AF, EH. Data interpretation: EH, NF, TKB, AF, FR. Drafting of the manuscript: TKB, EH, NF, KK. Revision of the manuscript content: NF, AO, MS, MJM, IN. All authors read and approved the final manuscript.

## Acknowledgements

The authors sincerely thank the staff of the BEH program at the research centers of Bushehr University of Medical Sciences and Tehran University of Medical Sciences for their diligent work in patient recruitment and coordination, and data management. The authors are equally grateful to all study participants, who willingly accepted the invitation and patiently completed the demanding measurements and examinations.

